# Association of cognitive impairment with lipid level changes in non-coronary artery disease participants in AllofUS

**DOI:** 10.64898/2026.11.16.26368254

**Authors:** Praveen Hariharan, Edward Hulten, Frank Sellke

## Abstract

**BACKGROUND:** The magnitude and direction of lipid changes in impaired cognitive disease (IC) remain unclear in patients without coronary artery disease (CAD). We sought to determine the association between changes in lipid levels and IC without CAD.

**METHODS:** We analyzed AllofUS (AoU) participants (age > 50 years with ≥2 lipids) enrolled from 2017 to 2023. We defined IC as having mild cognitive impairment or all-cause dementia, using ICD/SNOMED codes. We calculated delta lipids based on the earliest and latest lipids for each participant (deltaTC50-Total Cholesterol > 50 mg/dl reduction; deltaLDL30–Low Density Lipoprotein >30 mg/dl reduction; deltaHDL10-High Density Lipoprotein >10 mg/dl increase). We assessed the association between IC and delta lipids using logistic regression analysis, while adjusting for clinical factors, sociodemographics, and APOε4 allele. To compare longitudinal lipid changes between IC and non-IC participants, we plotted trajectory plots of TC, LDL, and HDL using a generalized additive model, adjusting for sex and APOε4 allele. Significance was defined as p ≤ 0.01 (Bonferroni-adjusted).

**RESULTS:** We identified 57,676 participants without CAD with at least two lipid levels, and 1,574 had IC. Sixty-one percent of participants were females, 65% were White, 15% were Black, and 11% were Hispanic. The proportion of IC was higher in participants with deltaTC50 (**3.9% vs 2.5%, p<0.001**), deltaLDL30 (**3.8% vs 2.4%, p<0.001**), and deltaHDL10 (**3.2% vs 2.6%, p=0.003**). IC was significantly associated with deltaTC50 (**OR:1.30;1.13-1.51, p = 0.003**), deltaLDL30 (**OR:1.36;1.19-1.55, p = 4.7e-06)** and deltaHDL10 (**OR:1.26;1.10-1.45, p = 7.0e-4)** after adjustment for clinical factors, sociodemographics, and APO (ε) genotypes. When observed significant differences in TC (**p=5.5e-5**), LDL (**p=3.2e-5**), and HDL (**p=1.1e-6**) trajectories between IC and non-IC, over life time.

**CONCLUSION:** In the AllofUS non-CAD cohort, we observed an association between IC and greater reductions in TC and LDL, and greater increases in HDL levels.

**Key Message:** **What is already known on this topic –** Lipid level changes observed with lifestyle changes and medical therapies are associated with decreased Coronary Artery Disease (CAD) events; however, their association with Impaired Cognitive (IC) disease (i.e., mild cognitive impairment or all-cause dementia) remains unclear in non-CAD participants.

**What this study adds –** Among non-CAD (consent age >50 years) participants with documented baseline and latest lipids (total cholesterol (TC), low-density lipoprotein (LDL), high-density lipoprotein (HDL)), we observed an association between IC and a greater reduction in TC (> 50mg/dl), LDL (>30mg/dl) levels, and an increase in HDL (>10 mg/dl) after adjusting for sociodemographics, clinical factors, and APOε4 allele. The association persisted after propensity score matching for sociodemographics, clinical factors, and APO (ε) genotypes. Further, when participants were stratified across APO (ε) groups and statin use, we observed the strongest magnitude of association between IC and lipid level changes in the APO ε3ε3 group. We also noted significantly different lipid trajectories in IC participants compared with non-IC participants, with the highest variation in HDL trajectories.

**How this study might affect research, practice or policy –** Our observations highlight the role of serial lipid assessment for evaluating IC in non-CAD participants and hypothesis generating for investigating the interaction of APO (ε) genotype and HDL in IC pathophysiology.

## INTRODUCTION

Age-associated Impaired Cognitive Disease (IC), i.e., all-cause dementia (ACD) and/or mild cognitive impairment (MCI), is a significant cause of morbidity in aging societies, with associated increased financial burden to health care systems and patients.^1^ While IC has a polygenic basis, the strongest IC-associated genes are in the chr 19q13.32 locus, and these loci are also significantly associated with lipid levels including total cholesterol (TC), low-density lipoprotein (LDL), and high-density lipoprotein (HDL).^2–4^ Multiple clinical studies have consistently shown that intensive TC and LDL reductions are associated with reduced coronary artery disease (CAD) risk; however, it is unclear whether changes in lipid levels confer similar IC risk reduction in patients without CAD.^5–9^ Further, no conventional lipid-modifying agents have been validated to reduce IC risk.^10–12^

Dysfunctional brain cholesterol homeostasis has been reported as a major pathophysiologic pathway in IC, and brain cholesterol synthesis rate decreases with aging after peaking in the fourth decade of life.^11,13–15^ While the brain constitutes 2% of body mass, it contains ∼ 23% of total body cholesterol.^13^ Further, peripheral cholesterol level changes are linked to dysfunctional brain cholesterol homeostasis through intermediate pathways.^11,13,16,17^ For instance, both baseline lipid levels and extreme fluctuations in lipid levels have been associated with IC.^7,17–20^ Both extremely low and high baseline TC were associated with poorer global cognitive scores in a large non-CAD cohort in Brazil.^19^ In the same study, higher baseline HDL was associated with poorer trail making test score that persisted in non-statin users.^18^ More recently, in ASPREE trial participants (≥ 65 years), high baseline HDL was associated with incident IC.^21^ Further, a recent study of the ADNI (Alzheimer’s Disease Neuroimaging Initiative) cohort by Kang et. al. reported an association between higher HDL and higher CSF (cerebrospinal fluid) p-tau levels and poor memory scores.^22^ Recently, a large-scale analysis by the EAD (European Alzheimer & Dementia) Biobank investigators reported that genetically predicted higher HDL levels were associated with increased odds for Alzheimer’s dementia (AD).^23^ However, it is unclear if patterns of lipid level changes are episodic or persistent in IC and if there are differences in lipid trajectories between IC and non-IC.

While considering the association between IC and lipid levels, factoring in APO (ε) genotypes and sex can help in dissecting the association more clearly.^7,16,17,20,24–26^ The APOε4 allele at the chr 19.q13.32 locus is one of the strongest genetic determinants of IC risk and is associated with higher baseline serum total cholesterol (TC), low-density lipoprotein (LDL), and lower high-density lipoprotein (HDL) levels.^4,27,28^ APOε4 carriers have lower plasma apoE and brain apoE levels, which is associated with impaired brain and peripheral cholesterol redistribution.^11,13,15,29^ However, the association of lipid level changes with IC in non-APOε4 carriers is not clear In addition, through drug-target Mendelian randomization (MR), HMGCR single-nucleotide variants (SNVs) associated with low LDL-C levels were associated with lower cognitive performance and brain cortical surface area.^30^

Further, post-menopausal women constitute > 60% of IC, and greater IC risk is noted in female APOε4 carriers as compared to male APOε4 carriers.^16,31–33^ Oxysterols like 24(S)-hydroxycholesterol (OH) reflect brain cholesterol metabolism, and 27-OH is linked to peripheral cholesterol levels; both oxysterols are linearly associated with higher estrogen levels, especially in female APOε4 carriers.^16^ Further oxysterols have been reported to counteract the negative effects of ovariectomy on memory in mice.^31^ Hence, oxysterols may represent a compensatory neuroprotective mechanism and changes in peripheral lipid levels may be reflective of oxysterol metabolism, which is likely modified by APO (ε) genotype and sex.^16^ In this context, large studies in a diverse cohort evaluating the association of IC and serial lipid level changes while accounting for APO (ε) genotypes and sex are lacking. Understanding the association between IC and lipid changes would provide physicians diagnostic tools for IC risk assessment and provide mechanistic insight in IC pathophysiology.

Hence, we sought to evaluate the association between IC and lipid changes (measured as the difference between the earliest recorded and latest levels) in non-CAD participants aged > 50 years at the time of enrollment in the diverse NIH AllofUS (AoU) cohort, enrolled between 2017 and 2023. We further dissected the association between IC and lipid changes across individual APO (ε) genotype groups, sex, and statin use. Finally, we compared lipid-level trajectory plots between IC and non-IC participants, adjusting for sex and APOε4 allele status.

## METHODS

### a) Study Design

**Figure 1** highlights the retrospective design. We report our study according to STROBE guidelines.

**Figure 1:**
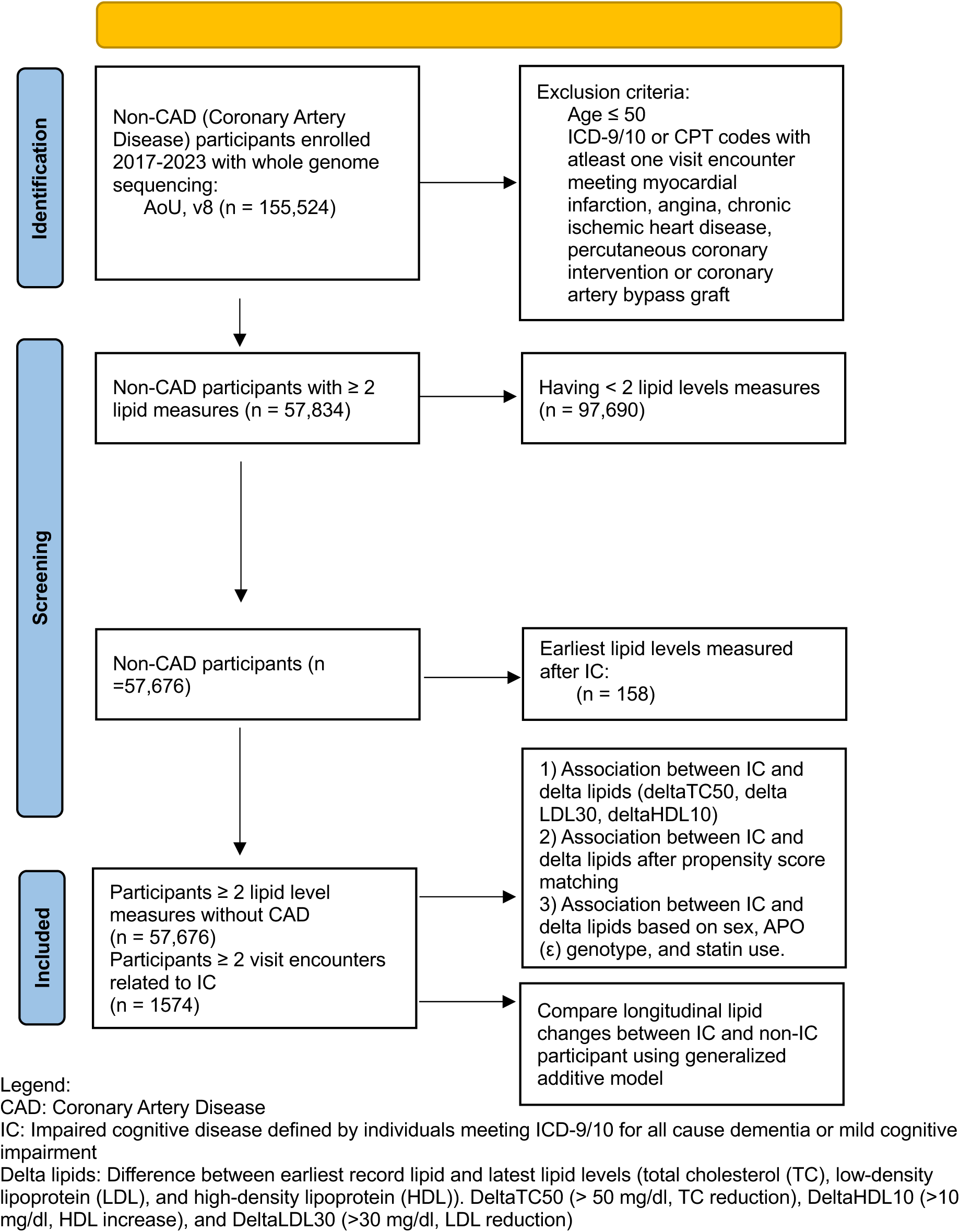
Study Design, *AllofUS* (AoU)

### b) Setting and Data Sources

In brief, the AoU prospectively assembles diverse participants across 50 healthcare organizations in the US and has gathered surveys, electronic health records (EHR), biosamples, and genomic data since 2017.^34^ AoU utilizes the Observational Medical Outcomes Partnership Common Data Model (OMOP CDM) based on SNOMED (Systematized Nomenclature of Medicine) and/or ICD 9/10 codes to standardize data.^34^ We used the AoU version 8 (AoU, v8) dataset (C2024Q3R9, released 2025) containing EHR data of more than 393,596 patients up until 2023.^35^

### c) Selection of Cohort

We used OMOP CDM v 5.3.1 concept codes and names, which are based on SNOMED and ICD-9/10 codes, to define CAD, IC, covariates, and used the associated index date of diagnoses (Details in Supplement 1).^36–39^

#### Inclusion criteria

Any AoU participant aged> 50years at the time of enrollment between 2017-2023 without CAD. We defined CAD as participant with a visit encounter meeting one of the following criteria: A history of myocardial infarction (MI) (ICD-9: 410.x-412.x; ICD-10: I21.X-I24.X); the presence of stable or unstable angina (ICD-9: 413.x; ICD-10: I20.X); a history of chronic ischemic heart disease (ICD-9:414.x; ICD-10: I25.X); a history of percutaneous coronary intervention (PCI, ICD-10: Z95.5, Z98.61) or CABG (ICD-10: Z95.1).^36,40,41^ All CAD events were captured in the EHR through 2023.

#### Exclusion criteria

AoU participants with < 2 documented lipid levels.

#### Primary outcome (IC)

We have defined IC when participants have 2 or more encounters meeting the ICD-9/10 diagnosis for all-cause dementia or mild cognitive impairment (290.X, 294.X, 331.X, F01.X, F02.X, F03.X, G30.X, G31.X).^36,37,42,43^ All IC events were captured via the EHR up until 2023. We defined IC to include the full spectrum of cognitive impairment and required a minimum consenting age of > 50 years at the time of enrollment. The inclusion of age cut-offs and ICD codes has been shown to achieve good accuracy in defining IC in large registries.^37,43^

### d) Predictors

1.1) Lipid level data (Supplement 1): To access lipid level data, we used the AoU, v8 dataset to extract all total cholesterol (TC), low-density lipoprotein (LDL), and high-density lipoprotein (HDL) measurements based on the corresponding concept ID (Details in Supplement 1) and recorded the earliest lipid levels (baseline lipids) and the most recent lipid levels (latest lipids), and calculated the magnitude of change in lipid levels separately (delta lipids). We finally restricted AoU participants with ≥ 2 lipid-level measurements.
1.2) Systolic Blood Pressure (SBP) data (Supplement 1): We obtained SBP data using concept ID and restricted it to participant-provided information collected at the time of enrollment. We recorded the lowest SBP when multiple measures were recorded at enrollment and categorized SBP (SBPcat) into groups corresponding to <130 mm Hg, between 130-160 mg Hg, and >160 mm Hg.
1.3) Statin use: We defined statin prescription use based on OMOP concept ID (21601855), which is the parent concept ID for all HMG-CoA reductase inhibitors.
1.4) Clinical covariates and genotyping: We further defined our covariates based on survey data and OMOP standard concept names and codes, which were based on SNOMED/ICD 9/10codes, and also recorded the index date of diagnoses.^36,38,39,44^ For our analyses, similar to other EHR-based studies, we ascertained clinical factors based on EHR OMOP diagnoses; otherwise, they were considered absent.^32,37,45^ We defined the APO (ε) genotype based on rs429358 (T/C) and rs7412 (C/T) single-nucleotide variants (SNV).^46^ We also grouped participants into APOε4 allele carriers based on the presence of the rs429358 (T/C) nucleotide variant.

### e) Standard Protocol Approvals, Registrations, and Patient Consents

Brown University Research Agreements and Contracting Committee reviewed our retrospective analysis proposal and approved the use of the AoU researcher workbench. In addition, we have reviewed and completed the AoU data access requirements and comply with the data user code of conduct for registered and controlled-tier data. No humans or animals are involved in this retrospective analysis.

### f) Statistical Analysis

#### 1) Primary Analyses

##### 1.1) Association between IC and delta lipids

For our primary analyses, we included participants without CAD and aged> 50 years at the time of enrollment who had> 2 lipid level measures. We then queried IC diagnoses for all participants and grouped them into IC and non-IC. Since our goal was to assess the association between IC and delta lipids (predictor), we excluded IC participants with the earliest lipid measurements after IC to reduce prevalent IC. We analyzed baseline characteristics across IC and non-IC participants using simple means and proportions. For univariate analysis, we used the chi-squared test. Because extreme fluctuations in individual lipid levels have been associated with IC, we assessed the association between IC and the magnitude of the difference between baseline and latest lipid levels.^7,20^ For this analysis, we quantified the magnitude of difference between baseline lipids (first TC, HDL, and LDL) and latest lipids (latest TC, HDL, and LDL) as delta TC, delta HDL, and delta LDL, respectively. We then categorized delta lipids as deltaTC50 (>50 mg/dL, reduction), deltaHDL10 (>10 mg/dL, increase), and deltaLDL30 (>30 mg/dL, reduction). To assess association between IC and delta lipids in CAD participants, we performed logistic regression for IC as dependent variable delta lipids as independent variable, while adjusting for demographics (age, sex, race), traditional clinical factors (diabetes, hypertension, hyperlipidemia, depression, ischemic stroke, obesity (BMI ≥ 30), obstructive sleep apnea, chronic kidney disease, smoking, alcohol use, antihypertensive use, antidiabetic use, statin use), social determinants (health insurance, education (college graduate and/or advanced degree), annual household income, employment status, and community deprivation index), and APOε4 allele carrier status. Since APO (ε) genotypes, sex, and statin use can modify the association between IC and delta lipids, we assessed the association between IC and delta lipids by running similar logistic regression models stratified by APO (ε) genotypes, sex, and statin use.

##### 1.2) Lipid level trajectory plots between IC and non-IC (Details in Supplement 2)

Because lipid levels fluctuate over the lifespan, we wanted to compare lipid-level trajectories between IC and non-IC participants.^20^ For this analysis, we performed a series of steps to extract all available lipid level data and merged the lipid levels with the non-CAD AoU cohort. With more than 0.5 million lipid level data points across all non-CAD participants, we summarized lipid values by the age of lipid measurements, sex, APOε4 carrier status, and IC status. We then modeled the summarized lipid measurements by IC status, adjusting for sex and APOε4 status using a generalized additive model (GAM).^19^ To create lipid trajectory plots, we generated prediction plots to obtain predicted lipid values at each age of lipid measurement based on the fitted GAM values. Finally, we plotted the predicted lipid values based on IC status and compared the weighted model difference between IC and non-IC. To compare the relationship between lipid trajectory plots and the average age of IC diagnosis, we added a vertical reference line at the average age of IC diagnosis in the trajectory plots. To further compare the age of the earliest and latest lipids in relation to IC diagnosis, we plotted lipid age and IC diagnosis age for IC and compared them with non-IC.

#### 2) Sensitivity Analysis (Details in Supplement 1/Supplement 2)

Propensity-score matched analyses:

Given that the traditional clinical factors in IC can confound the association between IC and delta lipids, we propensity-matched IC to non-IC for demographics, traditional clinical factors, social determinants, and APO (ε) genotypes. We repeated our regression analysis to assess the association between IC and delta lipids.

#### 3) Statistical tools

We performed all analyses in R, integrated within Jupyter Notebooks (a secure, access-controlled, cloud-based analysis environment) on the AoU researcher workbench. We used the matchit and samplesizeestimator packages for propensity-score matching and sample size estimation.^47^ We further used the mgcv package (Mixed GAM Computation Vehicle with Automatic Smoothness Estimation) for GAM analysis, ggplot2 for trajectory plots, and the forest package for forest plot analysis. For primary analyses, we performed post-hoc power calculations based on the cases (IC∼1500) and controls (non-IC∼56000). With a minimum 15% exposure prevalence (deltalipids) in controls, we would have 80% power at an alpha level of 5% to detect an odds ratio difference of 1.2 or more. For all analyses, we defined significance as Bonferroni-adjusted p ≤ 0.01 (0.05/3), based on 3 individual lipid categories.

## RESULTS

We included 57,676 non-CAD participants (IC = 1,574; Non-IC = 56,102) in our final analysis (**Figure 1**).

### 1) Baseline characteristics

When we compared baseline characteristics (**Table 1**), we noted that participants with IC were significantly older at the time of consent (71 years vs 66 years, p<0.001) than non-IC. Participants with IC had a significantly higher proportion of traditional clinical factors than non-IC participants. IC had a higher proportion of APOε4 allele carriers than non-IC (35.5% vs 26%, p<0.001). IC had higher proportions of APO ε3ε4 (28.0% vs 22%, p < 0.001) and APO ε4ε4 genotypes (5% vs 2%, p < 0.001) than non-IC. We noted a mean EHR data length of 15 years (SD=8.7).

**Table 1:** Baseline characteristics (AllofUS, v8)

|  | Non-IC (n=56,102) | IC (n=1,574) | P value |
|---|---|---|---|
| **Demographics\*** |  |  |  |
| Age at consent (mean, SD) | 66 (52-99, SD=7.6) | 71 (53-97, SD=8.5) | **p<0.001** |
| Female sex | 34,292 (61.1%) | 831 (52.8%) | **p<0.001** |
| **Race and ethnicity** |  |  |  |
| White | 37,311 (66.5%) | 1,016 (64.5%) | p=0.11 |
| Black | 8,271 (14.7%) | 202 (12.8%) | **p=0.04** |
| Hispanic | 5,864 (10.5%) | 196 (12.5%) | **p=0.01** |
| **Traditional clinical factors** |  |  |  |
| Depression | 18,884 (33.7%) | 994 (63.2%) | **p<0.001** |
| Ischemic Stroke | 2,393 (4.3%) | 242 (15.4%) | **p<0.001** |
| Hyperlipidemia | 41,379 (73.8%) | 1,332 (84.6%) | **p<0.001** |
| Hypertension | 35,843 (63.9%) | 1,262 (80.2%) | **p<0.001** |
| Diabetes | 15,046 (26.8%) | 608 (38.6%) | **p<0.001** |
| Obesity | 21,220 (37.8%) | 524 (33.3%) | **p<0.001** |
| Statin use | 29,605 (52.8%) | 1,051 (66.8%) | **p<0.001** |
| Antihypertensive use | 36,851 (65.7%) | 1,242 (78.9%) | **p<0.001** |
| Antidiabetic use | 14,740 (26.3%) | 538 (34.2%) | **p<0.001** |
| Obstructive sleep apnea | 12,124 (21.6%) | 640 (40.7%) | **p<0.001** |
| Chronic kidney disease | 7,133 (12.7%) | 360 (22.9%) | **p<0.001** |
| **Social determinants** |  |  |  |
| Health insurance | 53,412 (95.2%) | 1521 (96.6%) | **p=0.01** |
| Smoking | 8,140 (14.5%) | 276 (17.5%) | **p<0.001** |
| Alcohol Use | 3,826 (6.8%) | 224 (14.2%) | **p<0.001** |
| CDI (Low)† | 23,792 (42.4%) | 603 (38.3%) | **p<0.001** |
| CDI (Medium/High)† | 31,396 (55.9%) | 919 (58.4%) | **p<0.001** |
| Annual Income > \$75,000 | 21,181 (37.8%) | 393 (25.0%) | **p<0.001** |
| Highest Education | 29,465 (52.5%) | 771 (49.0%) | **p=0.006** |
| Employment (Retired) | 21,591 (44.6%) | 955 (60.7%) | **p<0.001** |
| **APOε4** (**rs429358) allele** |  |  |  |
| TT | 41,460 (73.9%) | 1,015 (64.5%) | **p<0.001** |
| CT/CC | 14,642 (26.1%) | 559 (35.5%) | **p<0.001** |
| **APO (ε) genotypes** |  |  |  |
| **APOε2ε2** | 374 (0.7%) | 10 (0.6%) | p=1 |
| **APOε2ε3** | 6,997 (12.5%) | 158 (10.0%) | **p=0.004** |
| **APOε3ε3** | 34,089 (60.8%) | 847 (53.8%) | **p<0.001** |
| **APOε2ε4** | 1,343 (2.4%) | 44 (2.8%) | p=0.34 |
| **APOε3ε4** | 12,195 (21.7%) | 440 (28.0%) | **p<0.001** |
| **APOε4ε4** | 1,104 (2.0%) | 75 (4.8%) | **p<0.001** |
|  | Type of IC |  |  |
| Mild cognitive impairment | NA | 1027 (65%) | **NA** |
| Alzheimer’s dementia | NA | 82 (5%) | **NA** |
| Vascular dementia | NA | 40 (3%) | **NA** |
| Other dementia | NA | 425 (27%) | **NA** |

\*Proportions in bold with P value <0.05 (Pearson's Chi-squared test, baseline group = CAD)
Obesity (Body mass index ≥ 30)
Highest Education: College graduate and/or advanced degree
IC: Impaired Cognitive Disease (defined as all-cause dementia or mild cognitive impairment)
†CDI: Community Deprivation index. CDI not reported in (n=1506) participants

### 2) Association of delta lipids with IC (n=57,676)

We observed greater declines in TC (18 ± 43 mg/dl vs 11 ± 39 mg/dl, p <0.001) and LDL levels (17 ± 38 mg/dl vs 12 ± 35 mg/dl, p <0.001) in IC compared with non-IC (**Table 1, Supplement**). When we stratified baseline and latest lipid levels by APO ε4 carrier status, we observed higher baseline TC and LDL and lower HDL levels among APO ε4 carriers compared with APO ε4 non-carriers (**Table 2, Supplement**). We further noted that while both male and female IC groups had higher deltaTC and deltaLDL than non-IC, only the female IC group had higher deltaHDL than non-IC (**Table 3, Supplement 1**). When we stratified participants across APO (ε) genotypes, we observed significantly higher deltaTC (18 ± 43 mg/dl vs 11 ± 39 mg/dl, p<0.001), deltaLDL (17 ± 36 mg/dl vs 12 ± 35 mg/dl, p <0.001) in IC as compared in non-IC among APO ε3ε3 and APO ε3ε4 genotype groups (deltaTC (20 ± 43 mg/dl vs 12 ± 40 mg/dl, p<0.001); deltaLDL (19 ± 38 mg/dl vs 13 ± 36 mg/dl, p <0.001). (**Table 4, Supplement).**

In the multivariable logistic regression model after adjusting for demographics, traditional risks, social determinants, and APO (ε) genotype groups, we observed significant association between IC and deltaTC50 (**OR:1.33;1.13-1.51, p = 3.1e-4**), deltaLDL30 (**OR:1.36;1.19-1.55, p = 4.6e-6),** and deltaHDL10 (**OR:1.26;1.10-1.45, p = 7.0e-4)** (**Figure 2**)

**Figure 2:**
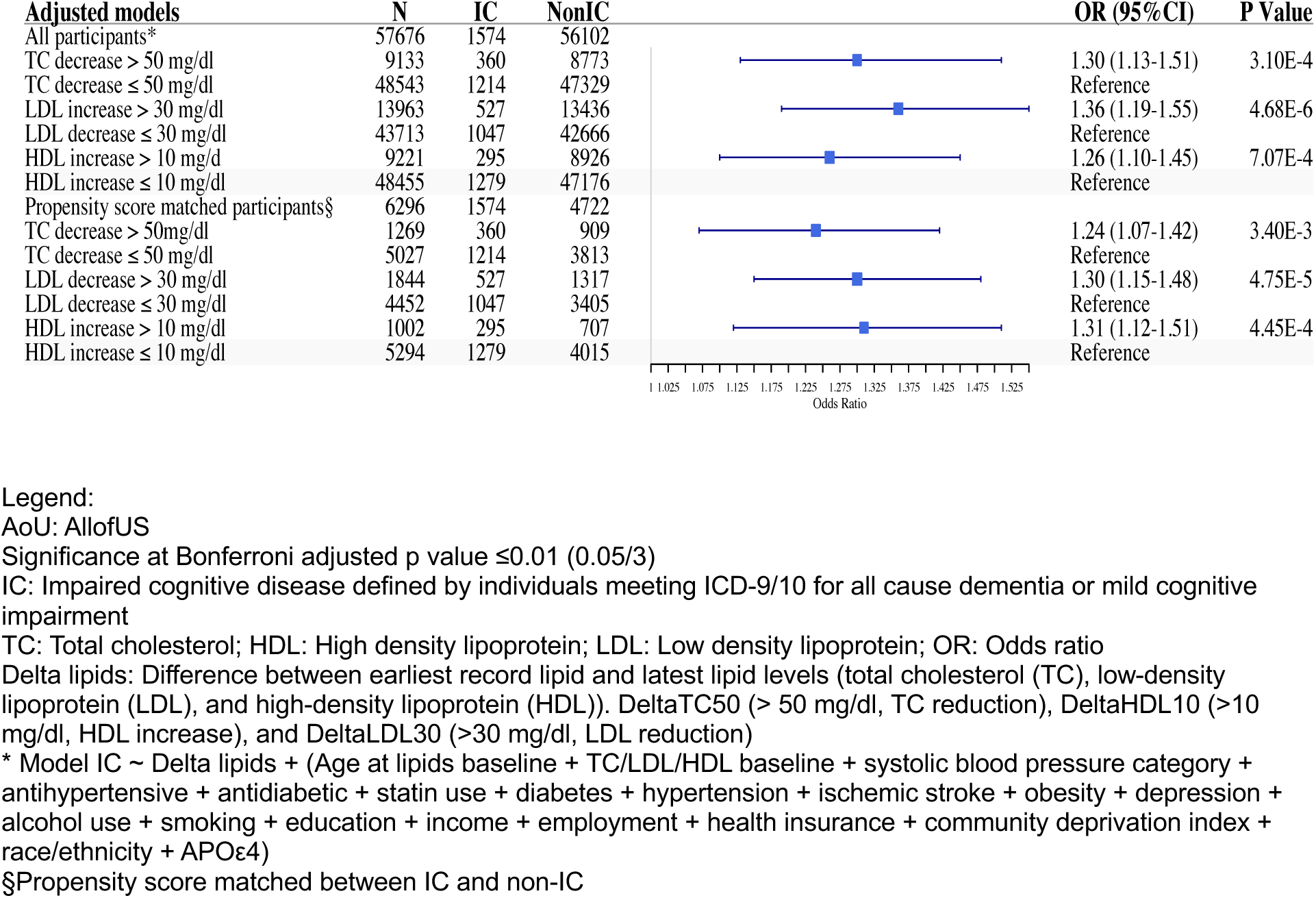
Association between IC and delta lipids in AoU.

### 3) Association of delta lipids stratified by APO (ε) genotype, sex, and statin use

When we stratified based on sex (**eFigure 1, Supplement 1**), while we observed persistent association between IC and deltaTC50 (**OR:1.42;1.15-1.74, p = 1.0e-3)** and deltaLDL30 (**OR:1.50;1.22-1.80, p = 5.5e-5)** respectively in males, we observed an association between IC and deltaLDL30 (**OR:1.29;1.07-1.55, p = 6.4e-3)** and deltaHDL10 (**OR:1.38;1.16-1.64, p = 3.5e-4)** in females. When we stratified by APO(ε) genotype groups, we observed persistent association of deltaTC50 (**OR:1.36;1.11-1.65, p=1e-3**), deltaLDL30 (**OR:1.40;1.17-1.68, p=2e-4**), and deltaHDL10 (**OR:1.27;1.05-1.52, p =0.01**) with IC among APO ε3ε3 genotype (**Table 5, Supplement 1**). Finally, when we stratified by statin use, we observed associations between IC and deltaTC50 (**OR: 1.69; 1.21-2.32, p=1.6e-3**) and deltaHDL10 (**OR: 1.61; 1.27-2.02, p=5.4e-5**) in non-statin users (Table 6, Supplement 1). Further, we observed an association between IC and deltaLDL30 in both statin users and statin non-users.

### 4) Lipid trajectory plots of IC and non-IC participants

After summarizing all TC, LDL, and HDL values by age at lipid measurement, IC status, sex, and APOε4 carrier status, we modeled mean TC, LDL, and HDL values as a function of IC status, adjusting for sex and APOε4 carrier status using GAM. We subsequently obtained predicted lipid values from the fitted GAM model. When we plotted the predicted lipid values, we noted significant differences in predicted TC (**p=5.5e-4**), predicted LDL (**p=5.5e-4**), and HDL values (**p=1.7e-6**) based on IC status (**Figure 3**). We observed lower HDL levels earlier in life, with a significant increase later in life among IC compared with non-IC. This may reflect compensatory mechanisms or underlying qualitative changes in HDL.^48^

**Figure 3:**
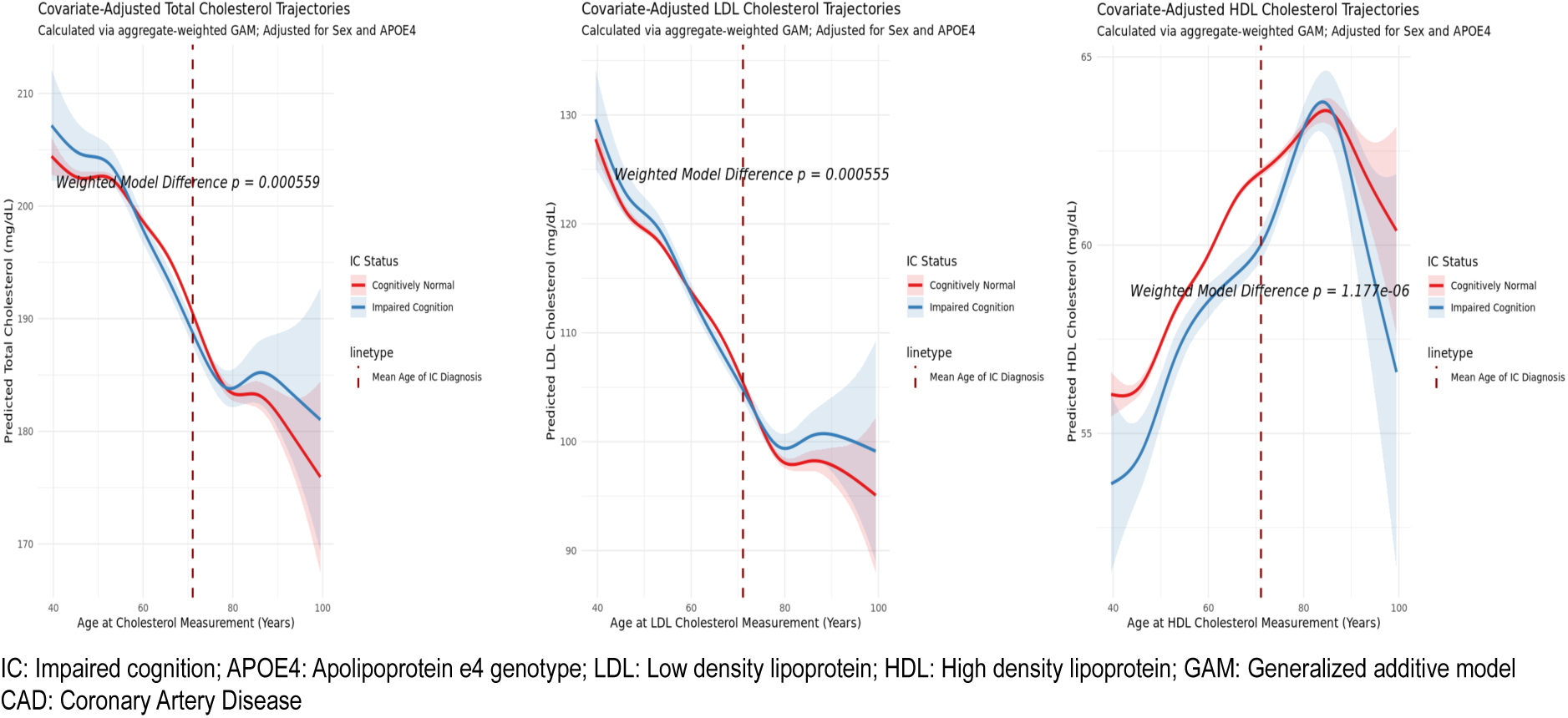
Lipid trajectory plots (All non-CAD participants)

### 5) Propensity Score Matched Analyses

**eFigure 2 (Supplement 1)** reports the standardized mean difference (SMD) propensity-matched plots after matching IC with non-IC participants. The total SMD between IC (n=1,574) and non-IC (n=56,102) reduced from 0.61 to 0.01 after matching all variables (IC=1,574, CAD=4,722, **Table 7 in Supplement 1**). After propensity-score matching for demographics, clinical factors, social determinants, and APO (ε) genotypes, between IC and non-IC, we observed a persistent association between IC and deltaTC50 (**OR:1.24;1.07-1.42, p =3.4e-3**), deltaLDL30 (**OR:1.30;1.15-1.48, p =4.7e-5),** deltaHDL10 (**1.31;1.2-1.51, p=4.4e-4**) respectively (**Figure 2**). **eFigure 3 (Supplement 1**) reports the age trajectory plots of the first and latest lipid levels and their relationship with IC diagnosis before and after propensity matching. The mean age at first lipid levels was 58.5 yrs (SD: 9.3 yrs) and at latest lipid levels was 68.1 yrs (SD: 8.3 yrs) before matching, and 61.3 yrs (SD: 9.6 yrs) and 70 yrs (SD: 9 yrs) after matching.

## DISCUSSION

In our large retrospective study of diverse non-CAD participants, we observed an association between IC and delta lipids (TC decrease > 50 mg/dl, LDL decrease > 30 mg/dl, HDL increase >10 mg/dl) after adjusting for demographics, clinical factors, social determinants, and APO (ε) genotype. In our stratified analysis, we observed the highest magnitude of association between IC and delta lipids in the APO ε3ε3 group compared to other APO (ε) genotype groups. e further noted significant differences in lipid-level trajectories between IC and non-IC, with the greatest variation in HDL trajectories. The novel aspect of our study includes comparing delta lipids and lipid trajectories between IC and non-IC participants in a large, diverse cohort while accounting for APO (ε) genotype and sex differences.

### Association of serum lipid level changes with IC

While dysfunctional brain cholesterol homeostasis has been reported as a major pathophysiological feature of IC, the association between plasma lipid changes and IC has been unclear.^11,13^ Further, no randomized trials or post-hoc trial analyses have demonstrated the benefit of statins in reducing cognitive decline; PROSPER, ASPREE, TIPS-3, and STAREE, with an average follow-up of 4-6 years, reported no association of statin use with short-term cognitive decline despite associated lipid level changes.^12,49–52^ The brain cholesterol synthesis decreases after the fourth decade of life, which genetic and lifestyle factors can influence, and the serum lipid level variations may be representative of these changes; however, the trials may not represent or measure the preclinical evolution of IC and only provide a snapshot of clinical course in a prespecified age window.^13,14^ In such situations, cohort studies can offer more insight. In our AoU cohort, we have observed significant variations in lipid level trajectories between IC and non-IC participants over time (**Figure 3**). Further, multiple clinical studies have reported that extreme fluctuations in lipid changes at various stages of life are associated with IC.^7,20^

### Association of lipid level changes with IC based on individual genetic architecture and sex

We observed that TC decrease >50 mg/dl and LDL decrease > 30 mg/dl were associated with IC in non-CAD participants, and the magnitude of association was highest in the APO ε3ε3 group. Consistent with other studies, we observed higher baseline TC and LDL levels among APO ε4 carriers than non-carriers (**Table 2, Supplement 1**)^27,28^ While brain cholesterol metabolism is believed to be independent of plasma lipid metabolism, recent studies have demonstrated an association of peripheral lipids/lipoprotein levels or lipid metabolites with several plasma neurodegenerative biomarkers like ptau, Nfl, GAFP, and abeta 42/40.^9,53^ In vitro studies have demonstrated that low cholesterol levels reduce hippocampal neuron synaptic release and extremely high cholesterol levels are cytotoxic to hippocampal neurons.^54,55^ However, cholesterol variation related neurotoxic effects are likely modified by APO (ε) genotype.^13,29^ In the brain, APOε lipoprotein plays a major role in neuronal cholesterol transport between astrocytes, neurons, and microglia.^29^ In a recent study by Victor et al., APOε4 microglial cell cultures obtained from iPSC (induced pluripotent stem cells) blunted neuronal activity and had higher extracellular cholesterol levels than APOε3 microglial cells.^13,29^ Hence, it is conceivable that APO ε4 non-carriers may be more prone to neuronal dysfunction related to plasma cholesterol reduction with aging, while APO ε4 carriers may be prone to excess plasma cholesterol-related neurotoxicity with aging.^29,56^ While APO ε4 carriers tend to have lower APOε lipoprotein levels than non-carriers, it is unclear if excess baseline plasma TC in APO ε4 is a compensatory mechanism earlier in life but associated with neurotoxicity later in life.^28,33,57^ This is supported by the fact that young APO ε4 carriers have greater performance in attention/recall/verbal fluency than non-carriers.^33,58^

We further noted an association between IC and deltaHDL10 (HDL increase >10mg/dL), especially in females. Plasma HDL particles contain more than 200 proteins and lipid cargo and are structurally correlated with brain APOE lipoprotein.^57^ While HDL has been extensively studied for its cardioprotective effects, the association of HDL with IC remains unclear.^21,23,57,59^ A recent Mendelian randomization study of IC participants reported that genetically predicted higher HDL levels were associated with IC in UK Biobank and other AD consortia.^23^ Further, a recent study by Kuilman et al. reported a positive correlation between triglyceride-rich HDL and neurodegenerative biomarker levels (ptau, Nfl, GAFP, and abeta 42/40) and an inverse association between HDL-cholesterol ester particles and neurodegenerative biomarkers.^53^ Further, HDL composition is variable based on physiologic states, and it becomes less cardioprotective in post-menopausal females.^57,60^ However, multiple in vitro studies have demonstrated that certain HDL subpopulations, such as smaller HDL-cholesterol, apoE-HDL, and early-stage HDL precursors, can reduce Aβ42/40 accumulation and stabilize the blood-brain barrier.^11,57^ Hence, the association of rising HDL with IC may suggest a physiologic compensatory mechanism or a shift toward pathologic HDL particles.^21,23,48,57,60^

### Lipid trajectories in IC

When we compared lipid trajectories between IC and non-IC participants, we observed significant differences in TC, LDL, and HDL trajectories by age in IC compared to non-IC (**Figure 3**). We observed the strongest variation in HDL trajectories between IC and non-IC participants, with lower HDL levels at younger ages and a steeper increase during later stages of life in IC compared to non-IC. A recent analysis of the European Alzheimer & Dementia Biobank demonstrated that genetically predicted higher HDL levels are associated with AD.^23^ The association of higher HDL levels with AD persisted after excluding loci from Chr 19. Further, qualitatively, HDL particles have been reported to evolve with aging, and the greater increase in HDL in IC may represent evolution to pathologic HDL.^48^ Hence, future studies assessing the association of IC based on variation of HDL levels, including qualitative HDL analysis, can be considered.^53,61^

### Limitations

Our retrospective study design is has limitations, including information bias, unmeasured confounding, and measurement bias. However, our study design using the AoU dataset, which has standardized data collection model that integrates decades of EHR data for each patient, can somewhat mitigate these biases. Given that AoU participant enrollment required informed consent, participants with severe IC phenotypes at the time of consent were likely excluded, and thus, we may be underreporting IC.^46^ We acknowledge that our IC definition exhibits heterogeneity; however, IC clinical phenotypes often overlap, share heterogeneous neuropathologies.^62^ Further, we increased the likelihood of an accurate diagnosis by restricting to patients aged > 50 years.^37,46^ When assessing the association of lipid level changes with IC, CAD can be a confounder, and CAD treatments can also be a confounder; hence, we restricted our analysis to the non-CAD group.^63^ However, we acknowledge the possibility of subclinical CAD that could have affected the association of lipid levels with IC. We used an EHR-based index date of diagnosis for our phenotypes and acknowledge that there could be some discordance between the “true onset of disease” and the EHR-recorded diagnosis date.^64^ While we had adequate power (>80%) for our primary analyses, we did not have enough power for all subgroup analyses. We also acknowledge that there may be heterogeneity in lipid level accuracy due to differences in inter-facility lab protocols; however, EHR-based lipid level measurements from large biobanks like AoU or UK Biobank have been used as predictors in other studies.^24,27^

In conclusion, among AoU non-CAD participants (age > 50 yrs), we observed that IC was significantly associated with delta lipids (TC decrease > 50 mg/dl, LDL decrease > 30 mg/dl, HDL increase > 10 mg/dl) and was highest in the APO ε3ε3 group. We also noted significant differences in lipid-level trajectories between IC and non-IC, with the greatest variation in HDL levels over the lifetime.

## Data Availability

We have shared all data including code book relevant to the manuscript. Any further individual level data can be shared on request to users having AllofUS controlled tier access.

## Code book

Code book retrieving lipid panel, and SBP data in Supplement 2

## Acknowledgments

We gratefully acknowledge AllofUs participants for their contributions, without whom this research would not have been possible. We also thank the NIH AllofUs Research Program for making available the participant data examined in this study.

## Author Contributions

The team had full access to all of the data in the study and take responsibility for the integrity of the data and the accuracy of the data analysis.

Concept and Design: Dr.Hariharan

Acquisition, analysis, or interpretation of data: Dr.Hariharan

Drafting of the initial manuscript: Dr.Hariharan

Statistical analysis: Dr.Hariharan,

Critical review of the manuscript for important intellectual content: Dr.Josee Dupuis, Dr.Edward Hulten, and Dr.Frank Sellke.

## Disclaimer

The views expressed are those of the authors and not necessarily those of the funders, NIH, or AllofUS research program.

## Consent Statement

All patients were enrolled in the AoU research program after informed consent.

## Ethics Statement

Patient and Public Involvement statements: While our outcomes and analysis does not involve direct patient input, our research priorities are in line with the AllofUS precision medicine initiative.

Ethics approval: Brown University Research Agreements and Contracting Committee reviewed our retrospective analysis proposal and approved the use of AoU researcher workbench. In addition, we have reviewed, completed AoU data access requirements and are in compliance with the data user code of conduct for registered and controlled tier data. There is no human/animal involved in this retrospective de-identified data analysis and hence it does not need to be reviewed and approved by the AoU IRB.

